# Advancing Genetic Diagnostics in Cardiovascular Disease: A Decade of Progress from the ClinGen Cardiovascular Domain Working Group

**DOI:** 10.64898/2026.12.18.26370903

**Authors:** V Novelli, P Ajuyah, M Bourbon, B Callewaert, JR Chora, WK Chung, E Crawford, De Backer, M DiStefano, E Edoh, BD Gelb, AM Glazer, W Hankey, A.J Hooper, J Ingles, CA James, E Jordan, MA Kelly, I Kullo, AP Landstrom, L Muiño Mosquera, E Owens, A van Ouwerkerk, AE Roberts, J Ross, S Stoddard, KC Tshering, P van Tintelen, A Waddell, J Ware, CL Welch, H Zouk, C Ford Gutierrez, C Thaxton, J Berg, RE Hershberger, the ClinGen Cardiovascular Clinical Domain Working Group

## Abstract

The rapid advancement of genomic sequencing poses significant challenges for the curation and classification of genes and genetic variants. To address this, the Clinical Genome Resource (ClinGen), an NHGRI-funded international initiative, established Clinical Domain Working Groups (CDWGs), including gene curation expert panels (GCEPs) and variant curation expert panels (VCEPs) to assess clinical relevance for precision medicine.

We report more than ten years of curation progress by the ClinGen Cardiovascular (CV) CDWG for inherited CV diseases. Since 2013, the CDWG has developed 20 expert panels involving 355 participants, 264 now active, from 24 countries. Specifically, 11 GCEPs evaluated over 350 gene-disease relationships including: arrhythmogenic right ventricular cardiomyopathy (24 curations), Brugada syndrome (11), catecholaminergic polymorphic ventricular tachycardia (11), congenital heart disease (99), dilated cardiomyopathy (72), heritable thoracic aortic aneurysm and dissection (11), long QT syndrome (16), pulmonary hypertension (25), short QT syndrome (7), and hereditary CV disease (79), that also includes hypertrophic cardiomyopathy (8). Notably, 213/355 (60%) curated gene–disease relationships lacked substantial evidence to justify inclusion in a diagnostic sequencing panel, whereas only 105/355 (30%) achieved Strong or Definitive evidence. This highlights the critical role of systematic expert curation in distinguishing clinically robust gene–disease relationships, supporting clinical genetic testing and patient management, from insufficiently validated associations. For variant curation, nine VCEPs completed the initial review phase (Step 1), with five fully approved, providing CV-specific recommendations for 12 genes and >800 published variant classifications.

These efforts have supported the global cardiovascular genetics community by evaluating gene-disease relationships and conducting variant curation, which has enhanced the clinical utility of genetic testing and harmonized gene and variant classifications worldwide.

## Introduction

Over the past two decades, major advances in genomic technologies have profoundly expanded our understanding of the genetic basis of human disease.^1^ High-throughput sequencing approaches have enabled the identification of millions of genetic variants across the human genome, revealing gene–disease relationships. However, the rapid accumulation of genomic data has created challenges for clinical interpretation as the functional and clinical significance of most human genetic variations remain uncertain.^2^ Limited gene-phenotype associations, inconclusive variant interpretation, lack of availability of well-curated evidence, and fragmentation of knowledge across independent databases have hindered the reliable translation of genomic discoveries into clinical care. This has resulted in limiting the clinical actionability of genetic variants and their usefulness in supporting clinical decision-making for precision care of patients.^3^

To address these challenges, collaborative initiatives have been established to promote systematic curation, interpretation, and sharing of genomic data. Among these is the Clinical Genome Resource (ClinGen); [//clinicalgenome.org] an initiative funded by the National Human Genome Research Institute (NHGRI), which was launched in 2013 as an international consortium dedicated to defining the clinical relevance of genes and genetic variants for use in clinical care.^4^ The ClinGen initiative was designed to bring together clinicians, researchers, experts from diagnostic laboratories, and computational scientists to develop standardized frameworks to evaluate gene–disease relationships and variant pathogenicity with open data sharing in publicly-accessible resources such as ClinVar (www.ncbi.nlm.nih.gov/clinvar/). Through this collaborative infrastructure, the central aim of ClinGen has been to provide publicly available, authoritative, evidence-based knowledge to support clinical decision-making and to improve the implementation of genomic medicine.

A central component of the ClinGen organizational structure is a network of Clinical Domain Working Groups (CDWGs), which coordinate curation activities across major disease areas.^5^ CDWGs and Expert Panels are established by engaging international experts across clinical medicine, molecular diagnostics, functional genomics, and translational research. Oversight is provided by a Leadership Group and a multidisciplinary Executive Committee, ensuring balanced representation across key expertise categories, geographic regions, and career stages. Trained biocurators support the panels through standardized data collection and preliminary analysis, while stringent conflict-of-interest policies guarantee that no individual expert with potential academic or financial bias acts as the sole arbiter of gene or variant pathogenicity assertions.^5^

These working groups assemble experts with complementary clinical and scientific expertise to define curation priorities, develop disease-specific recommendations, and establish expert panels to evaluate gene–disease relationships^6^ and variant pathogenicity.^7^Using centrally structured and validated algorithms, the Gene Curation Expert Panels (GCEPs) have systematically assessed the strength of evidence supporting associations between genes and diseases.^8^ Variant Curation Expert Panels (VCEPs) have developed gene- and disease-specific specifications of guidelines for variant interpretation and have performed classification of clinically relevant variants. ClinGen panels comprised of international teams of experts in specific fields have applied standardized ClinGen curation frameworks to integrate clinical genetic evidence, laboratory and related experimental data, and data published from population databases to generate transparent and reproducible classifications.

Cardiovascular disease represents a major focus of genomic medicine, as many inherited cardiac conditions—including cardiomyopathies, inherited arrhythmia syndromes, and heritable vascular disorders—are strongly influenced by rare genetic variation. Informed interpretation of gene–disease relationships and rare variant pathogenicity is essential for transforming genetic evaluation into an important tool in routine clinical practice for molecular diagnosis, risk stratification, cascade screening of family members, and clinical management.^9,10^ Recognizing these needs, the Cardiovascular Clinical Domain Working Group [www.clinicalgenome.org/working-groups/clinical-domain/cardiovascular-cdwg] was one of the first CDWGs established in 2013^4^ within the Clinical Genome Resource to coordinate the systematic curation of genes and variants associated with major heritable cardiovascular disease and to foster collaboration among international experts in cardiovascular genetics.

Here we present a comprehensive overview of the collective activities of the Cardiovascular Domain Working Group within the Clinical Genome Resource since its inception. We summarize the organization and development of the network, highlight the major achievements of the Gene Curation Expert Panels and Variant Curation Expert Panels, and discuss how these efforts have contributed to improving the interpretation of cardiovascular genetic variation and the clinical implementation of genomic medicine. Finally, we outline future directions for the continued advancement of collaborative curation efforts in cardiovascular genomics.

### Organization and Structure of the Cardiovascular CDWG

Over the past decade the Cardiovascular Clinical Domain Working Group (CV CDWG) established an international network of >350 experts—including adult and pediatric cardiologists, clinical and molecular geneticists, genetic counsellors and researchers—from over 20 countries (Figure 1). This collaborative framework was organized into eleven Gene Curation Expert Panels (GCEPs) and nine Variant Curation Expert Panels (VCEPs), each structured with a leadership team consisting of a Chair and a coordinator/scientific lead, selected by the ClinGen leadership, who guided the panel’s activities and facilitated collaboration among the various types of experts.

**Figure 1:**
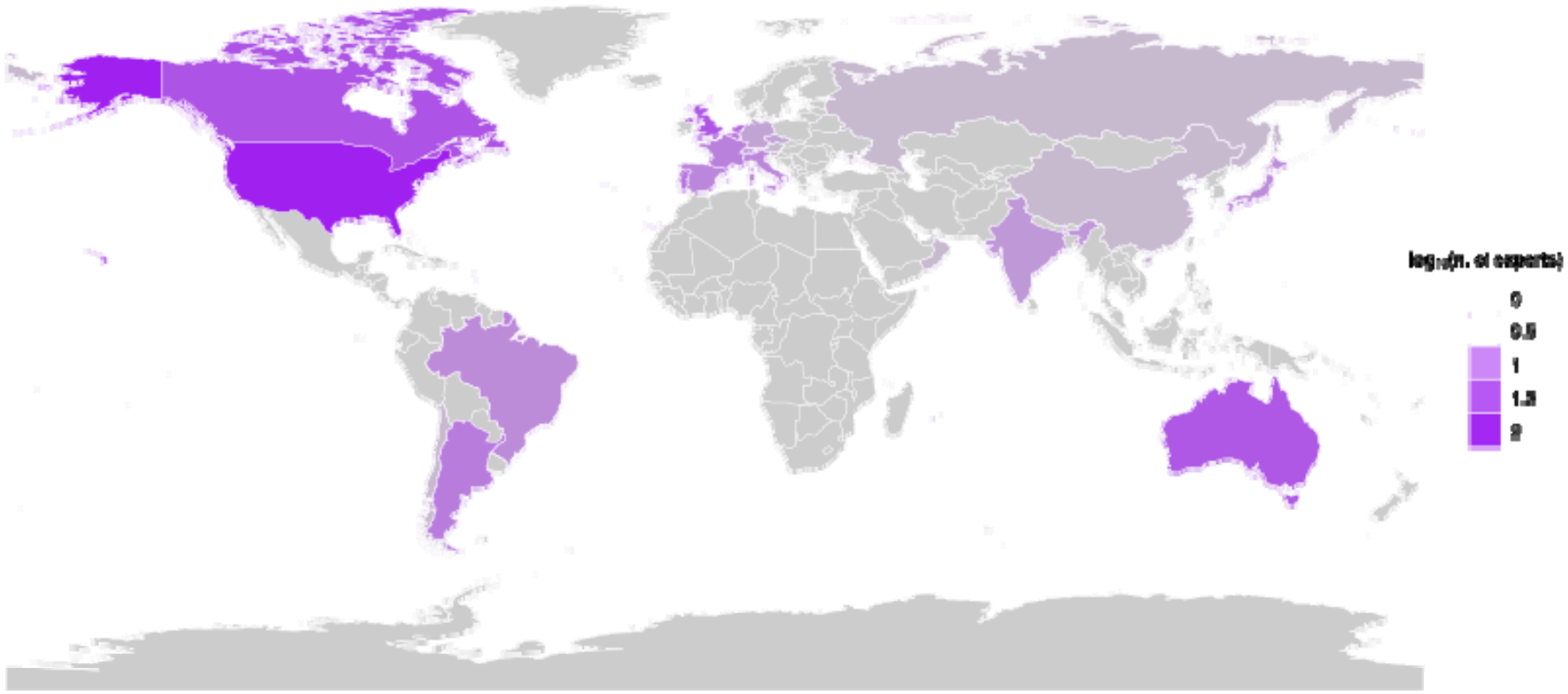
Distribution of active ClinGen members across the globe. The gradient colour, expressed in log_10_ scale, represents the number of members for each country.

Each expert panel focused on a specific inherited cardiovascular condition using standardized curation methodologies, systematically evaluating gene–disease relationships or proposing methods to classify clinically relevant rare variants. To date, coordinated efforts have produced comprehensive gene–disease validity assessments and disease-specific variant interpretation guidelines, the latter with over 800 publicly accessible variant classifications deposited into the ClinVar database [www.ncbi.nlm.nih.gov/clinvar].^11^ Both efforts have enhanced the accuracy, consistency, and clinical utility of cardiovascular genetic testing. Beyond generating curated genomic data, the CV CDWG has played a pivotal role in developing consensus standards for variant interpretation and fostering global collaboration among laboratories, clinicians, and researchers. By integrating multidisciplinary expertise and leveraging this hierarchical panel structure, the group has advanced the evidence base supporting precision cardiovascular genomics globally.

#### Gene Curation Working Group-GCEP

During the last ten years, the CV CDWG has coordinated gene and variant curation activities, through multiple expert panels. In particular, 11 GCEPs have systematically evaluated more than 350 gene–disease relationships across a broad spectrum of inherited cardiovascular conditions, including arrhythmogenic right ventricular cardiomyopathy^12^ (ARVC, 24 curations), Brugada syndrome^13^ (BrS, 11), catecholaminergic polymorphic ventricular tachycardia^14^ (CPVT, 11), congenital heart disease (CHD, 99), dilated cardiomyopathy^15,16^ (DCM, 72), heritable thoracic aortic aneurysm and dissection^17^ (HTAAD, 11), long QT syndrome^18^ (LQTS, 16), pulmonary hypertension^19^ (PH, 25), short QT syndrome^14^ (SQTS, 7), and hypertrophic cardiomyopathy^20,21^ (HCM,8). More recently, to address the continuous accumulation of new evidence, a Hereditary Cardiovascular Disease (HCVD) GCEP was established to periodically reassess genes previously classified as having insufficient evidence for disease association, as well as genes not currently curated by other GCEPs, ensuring that gene–disease validity classifications remain up to date. In this context, the HCVD GCEP has curated 71 gene-disease relationships, with an initial focus on cardiomyopathy, which accounts for approximately half of the curations from this group (Figure 2,3).

**Figure 2:**
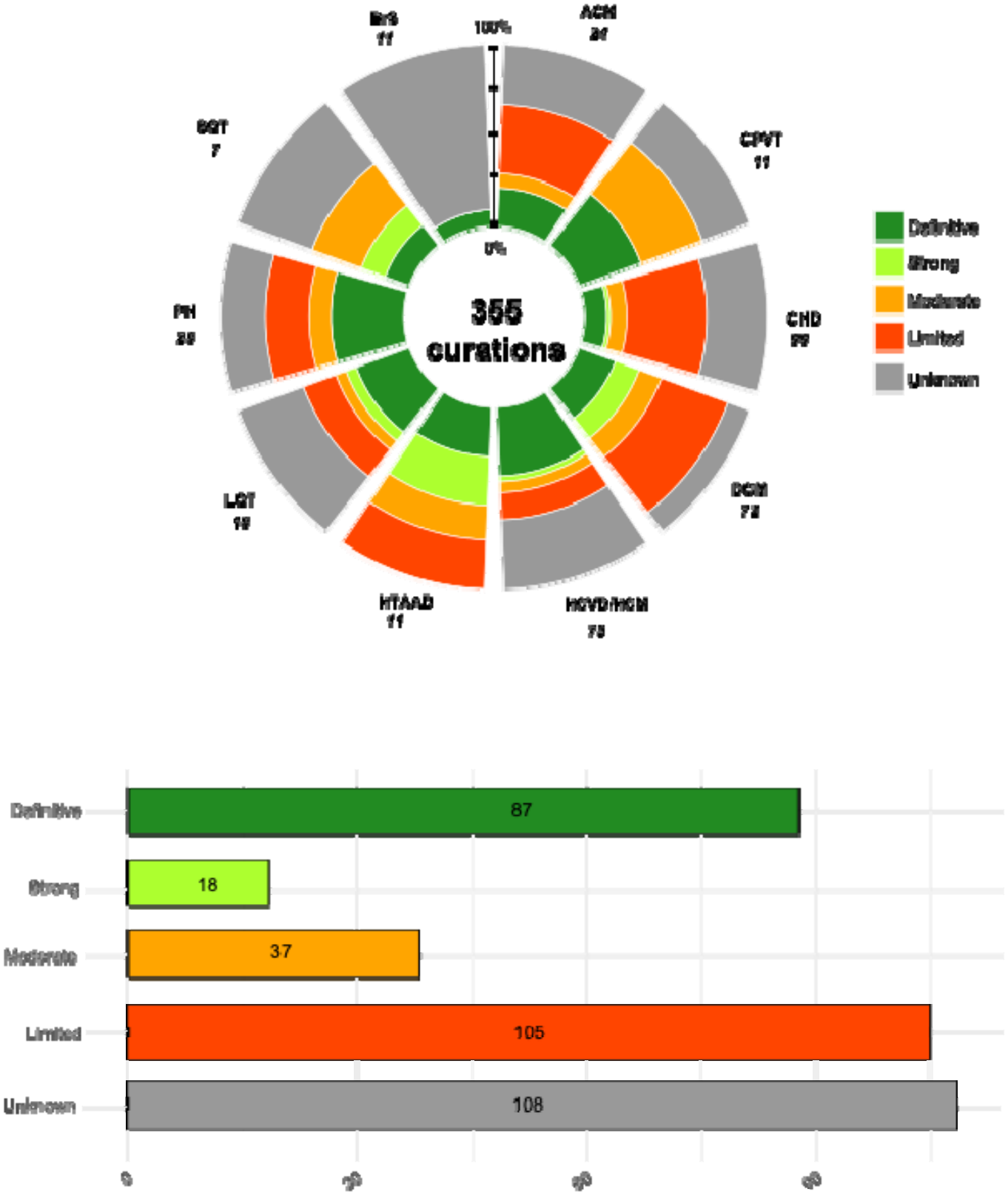
Gene-disease curations developed by Cardiovascular Domain Working Group. The circular plot illustrates the number of gene–disease curations performed and their corresponding levels of evidence supporting the association, categorized according to the strength of the gene–disease relationship. Horizontal bar plot shows the distribution of curations according to the strength.

**Figure 3:**
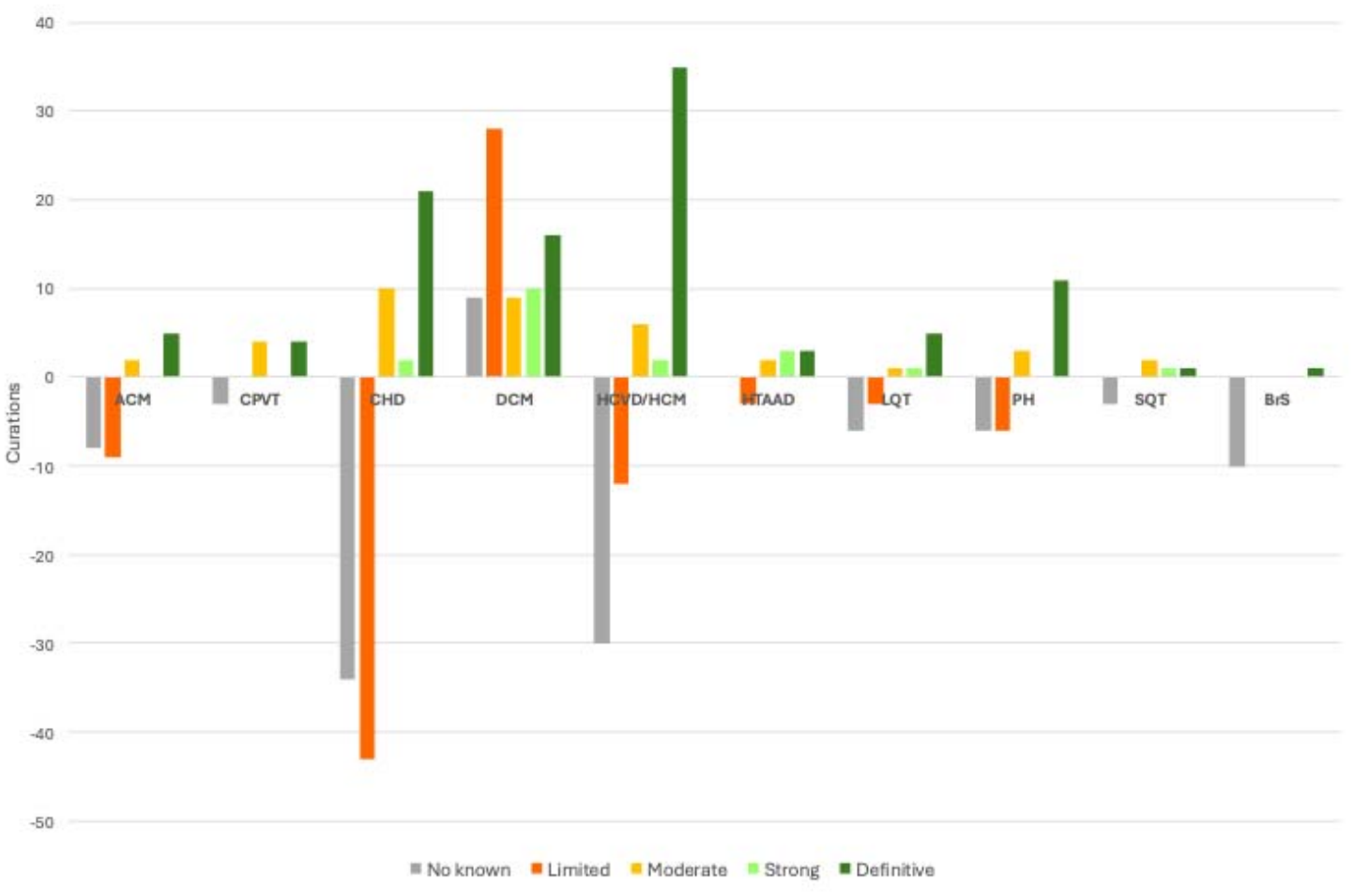
Results from GCEP. The bar plot illustrates the number of gene–disease curations and the corresponding strength of evidence for each GCEP.

Curations were performed using standardized evidence-based frameworks^6^ to assess the strength of gene–disease associations and to support the development of more accurate diagnostic gene panels.^22^ Among the curated relationships, 213 curations (60%) were found to have insufficient or limited evidence to justify their inclusion in diagnostic sequencing panels, highlighting the importance of systematic curation in preventing premature or overinterpretation of genetic findings. The remaining 142 gene–disease relationships demonstrated substantial levels of evidence for association, ranging from moderate to definitive that supports their use in clinical genetic testing diagnostic certainty and cascade familial screening. Notably, only 105 gene–disease relationships (29%, covering 89 genes) achieved a definitive or strong classification, the highest level of replicated evidence. The moderate level of association identified in the remaining 10% of curations have less genetic and experimental evidence but have reached a threshold for clinical relevance.

#### Variant Curation Working Group-VCEP

In parallel, the VCEPs of the Cardiovascular Domain Working Group have contributed to standardizing and refining the interpretation of genetic variants in inherited cardiovascular conditions. Building upon the American College of Medical Genetics/Association for Molecular Pathology (ACMG/AMP) framework,^23^ VCEPs develop gene- and disease-specific specifications, including quantitative thresholds, functional evidence, and disease-relevant clinical features, moving variant interpretation from generic ACMG/AMP criteria toward precise and clinically relevant classification. VCEPs also implement plans for sustained, periodic reassessments of established classifications. Such standardized approaches may resolve uncertainty and at times reduce VUS classifications. This continuous framework allows expert panels to dynamically incorporate new available evidence as population data or functional studies become available, ensuring that variant classifications remain contemporary and aligned with the evolution of scientific knowledge.

The VCEP application workflow requires VCEPs first to define their group and gene scope (Step 1), draft specific adaptations to the ACMG/AMP guidelines^23^ (Step 2), validate these criteria through a pilot curation of known variants (Step 3), and finally establish plans for sustained variant review to secure formal approval (Step 4).^24^ The approved recommendations are accessible at ://cspec.genome.network/cspec/ui/svi/. To date, nine VCEPs completed the initial review phase (Step 1), with five fully approved, including VCEPs for Cardiomyopathy, Familial Hypercholesterolemia, FBN1, Potassium Channel Arrhythmia, Pulmonary Hypertension (Figure 4). These expert-defined criteria have been systematically applied to variant curation, resulting in more than 800 reviewed and publicly available classifications via the ClinGen Evidence Repository (Erepo) and ClinVar, which are updated as new evidence emerges (Figure 5). Importantly, VCEP activities have contributed to reducing inter-laboratory variability, particularly for variants previously classified as of uncertain significance, and have improved the reproducibility and transparency of variant interpretation.^25–27^ Notably, the application of these criteria have proven crucial in recent studies where the use of VCEP-defined criteria significantly improved the consistency of variant classification and contributed to the reduction of variants of uncertain significance.^28^ Furthermore, the integration of VCEP-curated data into publicly accessible resources has facilitated their widespread adoption in both clinical and research settings, supporting more accurate genetic diagnoses and informed clinical decision-making. Collectively, these efforts have significantly advanced the harmonization of cardiovascular genomic interpretation and have provided a robust framework for the ongoing implementation of precision medicine in inherited cardiovascular disease globally.

**Figure 4.**
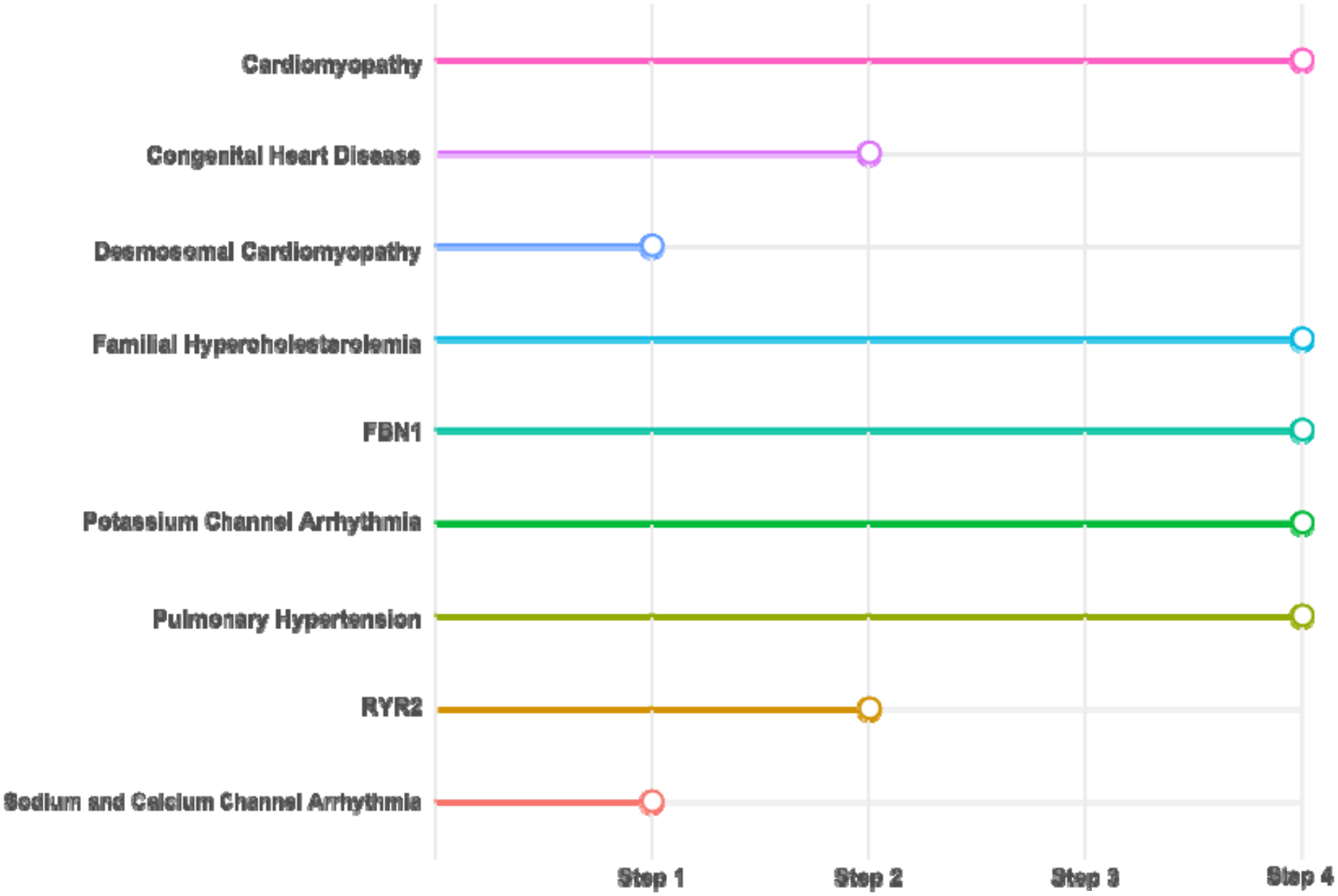
Results from VCEP. The lollipop graph illustrates the progress of the active VCEP through sequential steps of the VCEP curation workflow.

**Figure 5.**
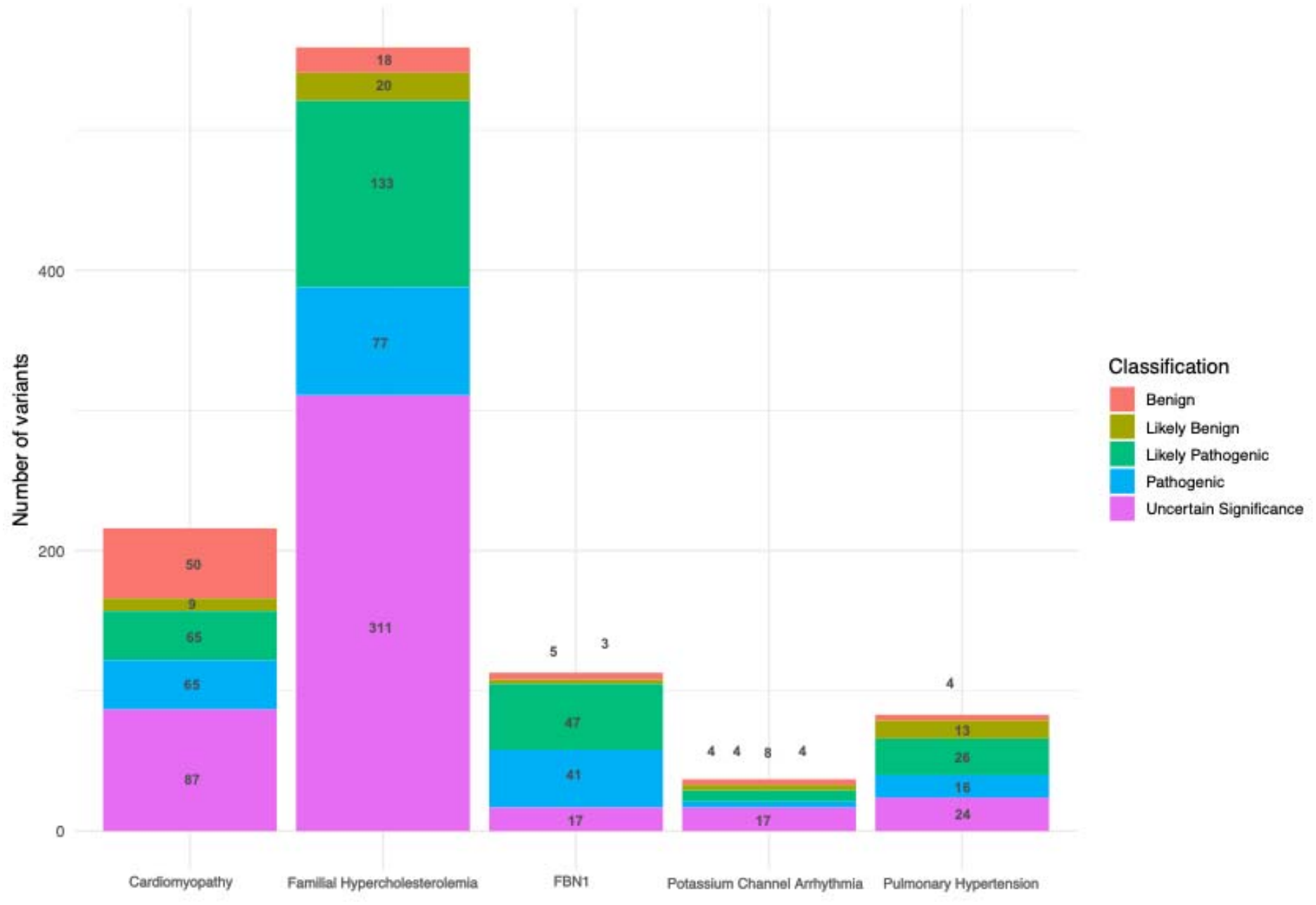
Overview of ClinGen publicly available resources for genetic test interpretation. Overview of freely accessible tools supporting genetic test interpretation: (A) the ClinGen Gene-Disease Validity resource provides expert assessment of gene–disease relationships; (B) the ClinGen Evidence Repository provides expert-curated variant classifications and supporting evidence; and (C) ClinVar aggregates variant classifications from submitters, with records updated through new or revised submissions when available.

### Translating GCEP and VCEP Findings into Clinical Practice

The translation of gene and variant curation into clinical cardiovascular practice has been demonstrated through multiple peer reviewed applications of ClinGen expert panels as cited above. Also, implementation of ClinGen Cardiomyopathy VCEP specifications to eight core sarcomere genes led to the reclassification of a significant fraction of VUSs, with 17.4 % of originally uncertain variants being reclassified—predominantly downgraded—thereby directly increasing diagnostic specificity and clinical actionability in hypertrophic cardiomyopathy (HCM) testing.^28^

These outcomes underscore that variant interpretation must not be treated as a static declaration but rather as a dynamic, evolving process, highlighting the crucial value of systematic variant reclassification. As functional data, segregation evidence, and large-scale population databases continuously expand, the periodic reassessment of previously ambiguous variants using disease-specific criteria, defined by the VCEPs, becomes essential to maintain diagnostic precision over time. This ongoing refinement has clinical and ethical implications: it prevents the underdiagnosis or undertreatment of individuals carrying uncertain variants, suggests timely cascade screening for the family member at risk, while conversely relieving the substantial psychological burden and avoiding inappropriate clinical examinations in patients whose variants are subsequently downgraded to benign.

Complementary work from the HCVD GCEP refined gene–disease relationships by stratifying 37 genes with definitive, strong, or moderate evidence for HCM and other inherited cardiovascular diseases.^20^ By informing optimized gene panel composition, this effort directly aligns with an equally important, dual contribution of the GCEP: the systematic identification of genes lacking sufficient clinical evidence, thereby enabling the removal of genes with spurious disease-relationships from diagnostic panels. Broader applications of VCEP derived, gene specific ACMG/AMP specifications in other cardiovascular domains—including *FBN1, LDLR* and channelopathy genes—have documented improved consistency and reproducibility of variant classification across international laboratories, ^29^ underscoring the utility of structured curation frameworks in harmonizing interpretation. Earlier foundational efforts also demonstrated the benefit of expert variant curation in reducing interpretative discordance,^24,30^ while methodology focused evaluations highlighted how cardiovascular specific criteria systematically outperform generic rules in precision and informativeness.^4,5^

Importantly, in the context of the 2022 and 2023 European Society of Cardiology (ESC) guidelines^31,32^, where genetic testing has assumed a central role in risk stratification and management of inherited cardiovascular disease, GCEP and VCEP activities have provided structured, evidence-based frameworks that allow clearer variant interpretation. This has enhanced the actionable value of genetic results, enabling clinicians to integrate variant-level data directly into patient management and therapeutic decision-making. Collectively, these implementations show that GCEP and VCEP recommendations may not only reduce VUS and conflicting interpretation rates but also strengthen the reliability, transparency, and clinical utility of cardiovascular genetic testing, bridging curated genomic evidence with actionable patient care.

### Future Perspectives

The ClinGen Cardiovascular CDWG aims to continue expanding and refining both gene and variant curation efforts to keep pace with the rapidly evolving landscape of cardiovascular genomics. One goal will be to shift from a phenotype-centric approach to defining cardiovascular diseases based on mechanistic models, molecular pathophysiology, and deeper understandings of how genetic variation leads to phenotypic variation. This approach will require expert groups to consider the fundamental principles of how diseases are defined and to engage in the “lumping and splitting” process outlined by ClinGen.^33^ Furthermore, it is recognized that various phenotypes may arise through heterogeneous mechanisms, including those initially appearing as monogenic^21^ that may rather be an amalgamation of rare variants^34^ and other multifactorial mechanisms, including common^35^ and intermediate effect variants.^36^ It is well understood in the field of genetics that monogenic conditions are subject to incomplete penetrance and variable expressivity with contributions from genetic and environmental modifiers.^37^ These principles are applicable to many if not most cardiovascular conditions. The literature is rapidly expanding that reveal mechanisms underlying phenotypic variation.^38–40^ Although to date the ClinGen classification structure has focused exclusively on monogenic mechanisms, future work can include approaches to unify genetic and genomic risk profiling.

Ongoing initiatives include periodic re-evaluation of genes previously classified as having limited or insufficient evidence, integration of emerging functional and population-level data, and expansion of disease-specific variant interpretation specifications to additional cardiovascular genes. The availability of high-throughput sequencing and large-scale population datasets will allow more precise assessment of gene–disease relationships and variant pathogenicity, supporting earlier and more accurate diagnoses. The ClinGen Cardiovascular CDWG also seeks to enhance the accessibility and usability of curated information for clinical laboratories, incorporating user-friendly platforms and decision-support tools that will facilitate the translation of curated genomic evidence into actionable clinical guidance. By encouraging grassroots participation, ClinGen will continue to enable global multidisciplinary teams across clinical care, diagnostics, and functional research to propose new initiatives and establish dedicated Expert Panels within its standardized framework. Through this international collaborative architecture and its rigorous evidence-based methodologies, the Cardiovascular Domain Working Group, is poised to further strengthen the clinical impact of cardiovascular genetic testing, improve patient management, and support the implementation of precision medicine in inherited cardiovascular disease worldwide.

## DATA AVAILABILITY

All gene–disease validity curations and variant classifications described in this study are publicly available on the Clinical Genome Resource (ClinGen) website (https://clinicalgenome.org) and in the ClinGen Evidence Repository (https://erepo.clinicalgenome.org).

